# Cardiac Myosin Inhibitors are Associated with Higher Coronary Flow Reserve in Patients with Hypertrophic Cardiomyopathy: An Exercise and Vasodilator Stress Study

**DOI:** 10.64898/2026.12.08.26369995

**Authors:** Olives Nguyen, James Hodovan, Miriam R. Elman, Mohammad Alqabani, Sadia Tanami, Israt Jahan, Daniel Kamna, Brian Davidson, Ahmad Masri

**Affiliations:** Knight Cardiovascular Institute, Oregon Health & Science University (Portland, OR, USA); OHSU-PSU School of Public Health, Oregon Health and Science University, Portland, Oregon, USA

## Abstract

**Background:** Coronary microvascular dysfunction contributes to symptoms and adverse outcomes in hypertrophic cardiomyopathy (HCM). Whether cardiac myosin inhibitors (CMIs), which reduce hypercontractility, affect myocardial perfusion is unknown.

**Purpose:** To characterize regional perfusion abnormalities in HCM and compare them between CMI-treated and untreated patients under vasodilator and exercise stress.

**Methods:** Patients with HCM without obstructive coronary artery disease prospectively underwent quantitative myocardial contrast echocardiography at rest, peak supine bicycle exercise, 5 and 15 minutes post-exercise, and vasodilator hyperemia. Myocardial blood flow (MBF) was measured in hypertrophied and non-hypertrophied segments. Coronary flow reserve (CFR) was the ratio of stress to resting MBF; the fractional recovery index (FRI) quantified post-exercise MBF return toward baseline. A subset of patients was studied both off and on CMI therapy.

**Results:** Of 51 patients (median age 59 years, 41% women; 84% nonobstructive), 24 (47%) were receiving a CMI. In untreated patients, vasodilator CFR was lower in hypertrophied than non-hypertrophied segments (median 1.60 [interquartile range 1.14–2.47] vs 1.97 [1.58–2.89]; p=0.011), reflecting higher resting MBF (78.4 [59.6–93.7] vs 55.2 [42.8–67.0] AU/s; p=0.003). CMI-treated patients had higher vasodilator CFR in hypertrophied segments (2.38 [1.73–3.28] vs 1.60 [1.14–2.47]; ratio of geometric means 1.55, 95% confidence interval [CI] 1.18–2.04; p=0.002), with higher hyperemic MBF (ratio 1.44, 95% CI 1.05–1.95; p=0.023) and similar resting MBF (ratio 0.93, 95% CI 0.73–1.17; p=0.513). The association persisted in the 43 patients without left ventricular outflow obstruction at the time of study or before treatment (CFR ratio 1.73, 95% CI 1.28–2.35; p<0.001). In 15 patients studied off and on CMI therapy, within-patient results were similar: hyperemic MBF and vasodilator CFR in hypertrophied segments were 1.49-fold (95% CI 1.13–1.96; p=0.008) and 1.55-fold (95% CI 1.02–2.36; p=0.040) higher on treatment. Between groups, exercise CFR in hypertrophied segments did not differ significantly (ratio 1.29, 95% CI 0.96–1.73; p=0.095), although it was higher on treatment within patients (1.33-fold; 95% CI 1.03–1.72; p=0.030); the treatment-by-stressor interaction was not significant (p=0.20). After exercise, MBF recovery in untreated patients was slower in hypertrophied than non-hypertrophied segments (FRI 49.6% vs 70.5% at 5 minutes; p=0.005). FRI did not differ by treatment, but the peak-to-5-minute MBF decline was larger with CMI in pooled segments (78.6 [47.8–129.0] vs 55.2 [21.7–79.4] AU/s; p=0.028).

**Conclusions:** In HCM, hypertrophied myocardium has reduced vasodilator CFR, explained by higher resting flow, and delayed post-exercise flow recovery. CMI treatment was associated with higher hyperemic MBF and vasodilator CFR, both between and within patients, including when patients with outflow obstruction were excluded. As CMIs do not act on the vasculature, these findings are consistent with improved microvascular function through reduced hypercontractility and improved relaxation.

**Condensed abstract:** Coronary microvascular dysfunction contributes to symptoms and adverse outcomes in hypertrophic cardiomyopathy (HCM), but whether cardiac myosin inhibitors (CMIs), which reduce hypercontractility, affect myocardial perfusion is unknown. Here we used quantitative myocardial contrast echocardiography during vasodilator and exercise stress in 51 patients with predominantly nonobstructive HCM, 24 of whom were receiving a CMI. In untreated patients, hypertrophied myocardium had lower vasodilator coronary flow reserve than non-hypertrophied myocardium, driven by higher resting flow. CMI-treated patients had 1.55-fold higher vasodilator coronary flow reserve in hypertrophied segments (95% confidence interval 1.18–2.04), reflecting higher hyperaemic flow with similar resting flow, and the association persisted when patients with outflow obstruction were excluded. A similar effect was seen within 15 patients studied both off and on CMI therapy (1.55-fold; 1.02–2.36). With exercise, between-group differences were smaller and not statistically significant. Because CMIs act on the sarcomere rather than the vasculature, these findings suggest that relieving hypercontractility may improve coronary microvascular function in nonobstructive HCM.

## Introduction

Chest pain and dyspnea on exertion are cardinal symptoms in patients with hypertrophic cardiomyopathy (HCM), yet the vast majority present without epicardial coronary artery obstruction^1–3^. Patients with HCM have distinct histopathologic abnormalities that prompted investigation of non-epicardial drivers of ischemia, with coronary microvascular dysfunction (CMD) proposed as a central mechanism^2,4–9^. Broadly defined as impaired augmentation of myocardial blood flow (MBF) in the absence of obstructive epicardial stenosis, CMD affects up to 40% of the HCM population^3,10^. CMD is a potent, independent predictor of disease progression and long-term cardiovascular outcomes, even in asymptomatic individuals^7,10–15^.

CMD is characterized by impaired coronary flow reserve (CFR), typically defined as below 2.0. Abnormal CFR can result from impaired hyperemic flow, increased resting flow or a combination of both. In HCM, multiple factors contribute to CMD, including reduced subendocardial arteriolar and capillary density, vessel intimal and medial thickening, perivascular fibrosis, altered endothelial vasoreactivity, and physical compression of intramural coronary arteries by hypertrophied myocardium^1,5,6,16,17^. At a global myocardial level, altered myocardial energetics, left ventricular outflow tract (LVOT) obstruction, elevated ventricular pressures, and altered cardiac-coronary coupling are also involved^4,18–26^.

Traditional medical therapies for HCM have not been well studied in randomized clinical trials, and there is little evidence on how they affect coronary physiology^27–29^. More recently, cardiac myosin inhibitors (CMIs) target the pathologic hypercontractility driving the disease and improve symptoms and myocardial mechanics^30–33^. CMIs act directly on the sarcomere and not on the coronary vasculature, and their effect on tissue-level microvascular perfusion is unknown^34^. It is unclear whether alleviating myocyte hypercontractility and reducing extrinsic compressive forces can mitigate downstream microvascular dysfunction. The effect of CMI therapy on MBF during exercise has not been studied.

We conducted a prospective study using quantitative myocardial contrast echocardiography (MCE) to compare regional and global myocardial blood flow between patients with HCM who were and were not receiving CMI therapy^35^. We compared measures of MBF and CMD during pharmacological (vasodilator) and physiological (exercise) stress across hypertrophied and non-hypertrophied segments. Vasodilator stress primarily tests vasoreactivity, whereas exercise also tests the effect of myocardial contractile mechanics on MBF (cardiac-coronary coupling). Our dual aims were to 1) characterize regional CMD in HCM and 2) determine whether CMI treatment is associated with differences in CMD

## Methods

### Study Design

This was a single-center prospective observational cohort study conducted on consecutive patients with HCM who agreed to participate, enriched for those on CMIs. Patients ≥18 years of age with echocardiographic evidence of left ventricular hypertrophy (LVH) ≥ 15 mm without a secondary cause or LVH ≥13 mm with a family history of HCM or documented pathogenic/likely pathogenic variant were eligible. Those with untreated obstructive coronary artery disease (≥ 50% left main coronary artery stenosis or ≥ 70% other major epicardial vessel stenosis), pregnancy, inability to exercise, or contraindication to regadenoson were excluded. All patients provided written informed consent, and the study was carried out in accordance with the provisions of the Declaration of Helsinki and the International Council for Harmonisation guidelines for Good Clinical Practice. The Oregon Health & Science University Institutional Review Board approved the study.

### Experimental protocol

Participants in the non-CMI cohort were free of CMI exposure for at least 5 half-lives prior to enrollment, whereas CMI-treated participants were at steady state on their CMI. Participants were instructed to abstain from caffeine and beta blocker use for 24 hours and to fast for 2 hours prior to the single-day multi-stage experimental protocol. A 20-gauge dual-port intravenous catheter was placed in the right antecubital vein for administration of an ultrasound-enhancing agent and vasodilator agent. Continuous 12-lead electrocardiogram, pulse oximetry, and intermittent blood pressure readings were obtained throughout the protocol. All MCE perfusion and two-dimensional echocardiographic images and hemodynamic data were obtained from participants in a recumbent, left lateral decubitus position. Participants underwent a standardized sequence of MCE perfusion imaging at rest, symptom-limited supine bicycle exercise stress, 5- and 15-minute post-maximal exercise recovery, and regadenoson-induced peak hyperemia (Figure 1). Symptoms and adverse events were recorded throughout the protocol.

**Figure 1.**
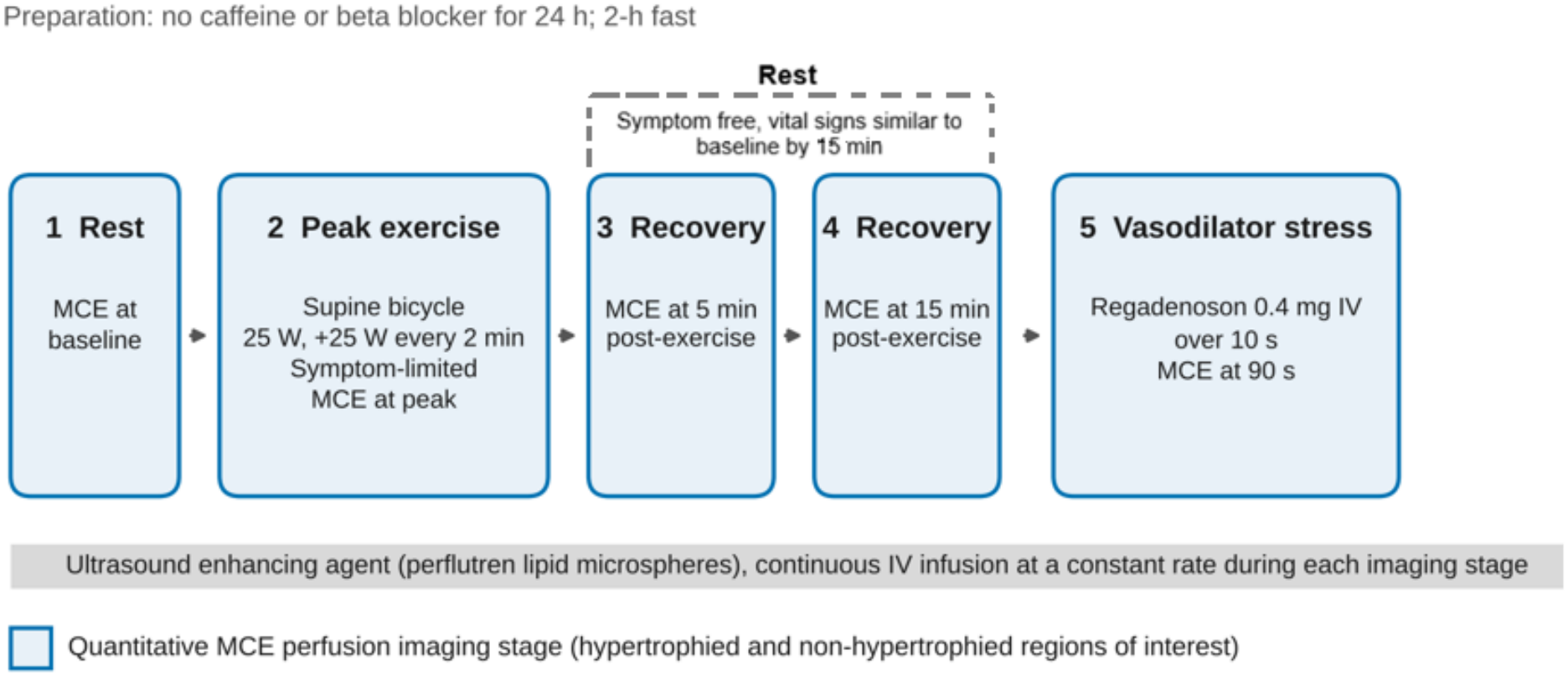
Myocardial perfusion imaging study protocol. Participants underwent the same five stages of MCE perfusion imaging at (1) rest (2) peak exertion supine bicycle exercise stress (3) 5-minute post-maximal exercise recovery (4) 15-minute post-maximal exercise recovery and (5) vasodilator induced peak hyperemia. h – hours, IV – intravenous, MCE –myocardial contrast echocardiography, mg – milligrams, min – minutes, s – seconds, W – watts.

Supine bicycle exercise started at 25 watts and increased by 25 watts every 2 minutes. Recovery MCE images were acquired 5 and 15 minutes after exercise. A rest period of at least 15 minutes following exercise was observed, after which participants were required to be free of symptoms and have vital signs back to baseline. Vasodilator stress was then performed with 0.4 mg intravenous regadenoson (*Astellas Pharma Inc.*, Tokyo, Japan), injected over 10 seconds. MCE perfusion imaging was then repeated 90 seconds after injection, during maximal pharmacologic hyperemia^36^.

### Myocardial contrast echocardiography

Echocardiographic myocardial perfusion imaging (*Epiq 7c, Philips Ultrasound*, Andover, MA) was performed using an S5-1 sector array transducer at a centerline frequency of 1.8 MHz. Contrast-specific imaging using multi-pulse amplitude-modulation was used at a mechanical index of 0.12-0.24. Overall gain was optimized to levels just under those that produced background myocardial speckle. MCE images were acquired in the 4-chamber, 3-chamber, 2-chamber, and apical long axis planes. An ultrasound enhancing agent consisting of lipid-shelled microbubbles with a gas core containing octafluoropropane (*Definity*, *Lantheus Medical Imaging*, North Billerica, MA) was used for myocardial contrast. Activated Definity (1.3 ml) was diluted to 30 mL total volume in normal saline. The infusion rate was kept constant at 110 mL/hour (1.85 mL/minute). Once steady state was achieved, a transient 5-frame high power (mechanical index >0.9) sequence was applied to destroy microbubbles in the myocardium through inertial cavitation solely in the ultrasound imaging sector timed to end-systole. Continuous non-destructive imaging (low mechanical index) was then performed until complete visual replenishment of the myocardial contrast signal had occurred. All stages used the same ultrasound settings and contrast infusion protocol, and all images were acquired by the same sonographer with more than 10 years of experience in MCE imaging.

### Parametric kinetic modeling

Quantitative MBF was measured by fitting myocardial contrast arbitrary pixel intensity signal over time to a one minus exponential kinetic model (y = A(1 − e−^βt^)), where *y* is signal intensity at time *t*, *A* is the full replenishment plateau intensity reflecting relative microvascular blood volume, and *β* is the rate constant reflecting microvascular blood flux rate. MBF was then calculated as the product of A and β. With each imaging sequence, the first frame after inertial cavitation was digitally subtracted from all subsequent frames and background-subtracted time-intensity data were fit to the above function (Figure S1, *see replenishment curve*)^35^. MBF is measured in arbitrary pixel intensity units per second (AU/s).

CFR was calculated as the ratio of peak stress MBF (vasodilator hyperemia or peak exercise) to resting MBF. A CFR <2.0 was considered abnormal^13–15^. At least two image sequences were analyzed for each myocardial region at each stage of the protocol and values were averaged. Values are reported as median (Q1-Q3).

### Data analysis and endpoints

Analysis was performed by readers blinded to CMI treatment and protocol stage. Myocardial regions of interest (ROIs) were identified by consensus, including readers with over a decade of experience in MCE analysis. Image sequences with optimal microbubble destruction and minimal attenuation or artifact were selected for analysis. ROIs were selected in both a hypertrophied segment and a remote, non-hypertrophied segment, typically at the same level in a separate myocardial wall when possible (e.g. asymmetric HCM phenotype; Figure S1, *see encircled regions*). Selected ROIs for each patient were kept consistent through all stages of the protocol for quantitative analysis with a dedicated software analysis tool (*Narnar, version 1.5.0,* Portland, OR). For technical reference only, five consecutive non-HCM participants without obstructive coronary artery disease who underwent vasodilator stress MCE by the same sonographer were included as controls.

The primary endpoints of this study were regional and pooled (1) MBF, (2) CFR and (3) differences in MBF from baseline to peak stress, which was defined as maximal vasodilatory hyperemia (ΔMBF _vaso - BL_). Secondary endpoints included the same measures but with maximal exertion supine bicycle (ΔMBF _ex - BL_) representing peak stress. Exploratory endpoints included difference in MBF during maximal exertion supine bicycle stress and recovery (ΔMBF _ex – *x*_) and the fractional recovery index (FRI *_x_*), calculated as a proportion of recovery using the following formula: (MBF at peak exercise − MBF at time x) / (MBF at peak exercise − MBF at baseline) × 100, where x represents the time post-exercise.

### Paired analysis

In a subset of 16 patients, the protocol was performed both off and on CMI therapy. One patient who was not taking their CMI as directed was excluded, leaving 15 patients with paired data.

### Statistical analysis

Because this was the first evaluation of CMI therapy on quantitative myocardial perfusion, sample size calculations were not performed *a priori*. Baseline patient characteristics were summarized using means with standard deviations or medians with (Q1-Q3) for continuous variables, according to normality, and frequencies with percentages for categorical variables. Between-group comparisons (CMI-treated vs. untreated) were conducted using two-sample *t*-tests or Wilcoxon rank-sum tests for continuous variables, and chi-square or Fisher’s exact tests for categorical variables. Non-normally distributed variables were analyzed with Wilcoxon signed-rank test. Primary perfusion hypotheses were evaluated within hypertrophied, non-hypertrophied, and overall pooled myocardial segments. Pooled comparisons were calculated using patient-level averages across regions so that each patient contributed a single value to these analyses. CFR and MBF were log-transformed, and between-group effects were reported as ratios of geometric means and compared using Welch’s t-test. Between-group effect sizes were estimated for MBF using the Hodges–Lehmann method. Vasodilator and exercise CFR were compared within patients using the Wilcoxon signed-rank test. The treatment-by-stressor interaction was tested by comparing the log ratio of vasodilator to exercise CFR between groups. Two sensitivity analyses were performed. First, the between-group comparison was repeated with the CMI group restricted to patients receiving aficamten, excluding the 4 patients receiving mavacamten. Second, the between-group comparisons were repeated in patients without significant LVOT obstruction at the time of study or before CMI initiation. In patients studied both on and off CMI therapy, log-transformed values were compared using a paired t-test and reported as on-treatment to off-treatment ratios of geometric means with 95% confidence intervals (CIs). Agreement between the within-patient and between-group estimates was assessed with a z-test on the difference in log ratios, allowing for patients who contributed to both analyses (P interaction). Statistical significance was set at a two-sided P value <0.05, with no adjustment for multiple comparisons. Analyses were performed in R version 4.5.3 (R Core Team, Vienna, Austria) and Python version 3.13 (Python Software Foundation, Wilmington, DE, USA).

## Results

### Patient characteristics

Fifty-one patients with HCM were enrolled, and all completed the exercise and vasodilator protocols without adverse events. Median age was 59 years (41–66), 21 (41%) were women, and 24 (47%) were receiving a CMI (aficamten in 20 [83%], mavacamten in 4 [17%]). Clinical characteristics were similar between groups (Table 1), with two exceptions. CMI-treated patients were less symptomatic (New York Heart Association [NYHA] class I in 14 [58%] vs 5 [19%]; p=0.013 across classes) and more often had a pacemaker (6 [25%] vs 1 [4%]; p=0.042). Hypertension tended to be more frequent in untreated patients (15 [56%] vs 7 [29%]; p=0.058). Prior septal reduction therapy (11 patients, 22%) and background medical therapy did not differ between groups.

**Table 1.** Baseline clinical characteristics of the HCM cohort.

| **Variable** | **Overall<br>(n = 51)** | **No CMI<br>(n = 27)** | **CMI<br>(n = 24)** | **P** |
|---|---|---|---|---|
| Age, median (IQR), years | 59.0 (41.0, 66.0) | 59.0 (32.0, 68.0) | 59.5 (45.0, 64.5) | 0.617 |
| Female, n (%) | 21 (41.2) | 8 (29.6) | 13 (54.2) | 0.076 |
| White, non-Hispanic, n (%) | 41 (80.4) | 23 (85.2) | 18 (75.0) | 0.347 |
| BMI, mean (SD), kg/m<sup>2</sup> | 30.6 (5.0) | 29.9 (4.9) | 31.5 (5.1) | 0.267 |
| Septal reduction therapy, n (%) |  |  |  | 0.300 |
| Myectomy | 10 (19.6) | 7 (25.9) | 3 (12.5) |  |
| Alcohol septal ablation | 1 (2.0) | 0 (0.0) | 1 (4.2) |  |
| Apical variant, n (%) | 15 (29.4) | 6 (22.2) | 9 (37.5) | 0.232 |
| NYHA functional class, n (%) |  |  |  | 0.013 |
| I | 19 (37.3) | 5 (18.5) | 14 (58.3) |  |
| II | 22 (43.1) | 15 (55.6) | 7 (29.2) |  |
| III | 10 (19.6) | 7 (25.9) | 3 (12.5) |  |
| **Comorbidities, n (%)** |  |  |  |  |
| History of CAD | 12 (23.5) | 7 (25.9) | 5 (20.8) | 0.669 |
| History of PCI | 3 (5.9) | 2 (7.4) | 1 (4.2) | >0.999 |
| Hypertension | 22 (43.1) | 15 (55.6) | 7 (29.2) | 0.058 |
| Hyperlipidemia | 31 (60.8) | 17 (63.0) | 14 (58.3) | 0.735 |
| Type 2 diabetes | 7 (13.7) | 4 (14.8) | 3 (12.5) | >0.999 |
| Atrial fibrillation/atrial flutter | 21 (41.2) | 11 (40.7) | 10 (41.7) | 0.947 |
| Pacemaker | 7 (13.7) | 1 (3.7) | 6 (25.0) | 0.042 |
| History of NSVT/VT | 30 (58.8) | 13 (48.1) | 17 (70.8) | 0.100 |
| ICD | 26 (51.0) | 13 (48.1) | 13 (54.2) | 0.668 |
| **Medication use, n (%)** |  |  |  |  |
| Aficamten* | 20 (39.2) | 0 (0.0) | 20 (83.3) | — |
| Mavacamten* | 4 (7.8) | 0 (0.0) | 4 (16.7) | — |
| Beta blocker | 25 (49.0) | 15 (55.6) | 10 (41.7) | 0.322 |
| Calcium channel blocker | 6 (11.8) | 3 (11.1) | 3 (12.5) | >0.999 |
| Anti-arrhythmic | 5 (9.8) | 2 (7.4) | 3 (12.5) | 0.656 |
| Anticoagulant | 17 (33.3) | 11 (40.7) | 6 (25.0) | 0.234 |
| Antiplatelet | 7 (13.7) | 3 (11.1) | 4 (16.7) | 0.693 |
| Ranolazine | 5 (9.8) | 3 (11.1) | 2 (8.3) | >0.999 |

BMI – body mass index; CAD – coronary artery disease; CMI – cardiac myosin inhibitor; HCM – hypertrophic cardiomyopathy; ICD – implantable cardioverter-defibrillator; IQR – interquartile range; NSVT – non-sustained ventricular tachycardia; NYHA – New York Heart Association; PCI – percutaneous coronary intervention; SD – standard deviation; VT – ventricular tachycardia. \*Aficamten and mavacamten use is restricted to the CMI group by definition; no between-group comparison was performed.

Wall thickness, left ventricular (LV) mass index and LVOT gradients were similar between groups (Table 2). Median maximal wall thickness was 19.6 mm (17.4–23.4), and resting and provoked LVOT gradients were 10 (6–14) and 12 (6–28) mmHg, with 45 patients (88%) having a resting LVOT gradient <30 mmHg and a Valsalva LVOT gradient <50 mmHg at the time of study. Of the 6 patients with resting LVOT gradient ≥ 30 mmHg or Valsalva LVOT gradient ≥ 50 mmHg, 4 were untreated, and 2 were on aficamten with residual gradients (resting 14 and 33 mmHg, Valsalva 59 and 49 mmHg, respectively). Additionally, two patients on CMIs were originally obstructive but had no residual LVOT gradients, resulting in 43 patients (84%) having nonobstructive HCM, with no obstructive LVOT gradients at the time of study or before treatment.

**Table 2.** Echocardiographic and exercise parameters.

| **Variable** | **Overall<br>(n = 51)** | **No CMI<br>(n = 27)** | **CMI<br>(n = 24)** | **P** |
|---|---|---|---|---|
| **Echocardiographic measurements** |  |  |  |  |
| Resting IVSd, mean (SD), mm | 18.2 (5.5) | 19.0 (5.7) | 17.4 (5.1) | 0.315 |
| Resting IVSs, mean (SD), mm | 21.4 (5.4) | 22.2 (5.7) | 20.6 (5.1) | 0.313 |
| Resting maximum LV wall thickness, median (IQR), mm | 19.6 (17.4, 23.4) | 20.4 (17.5, 24.1) | 19.5 (17.2, 22.0) | 0.313 |
| Resting LV EDV, mean (SD), mL | 84.4 (32.9) | 83.7 (30.6) | 85.2 (36.0) | 0.869 |
| Resting LV ESV, median (IQR), mL | 16.2 (13.5, 29.8) | 15.8 (12.8, 24.6) | 23.8 (14.7, 35.4) | 0.052 |
| Resting LVEF, median (IQR), % | 74.8 (67.5, 82.3) | 74.9 (70.6, 84.8) | 71.9 (64.7, 79.0) | 0.029 |
| Resting fractional shortening, mean (SD), % | 37.2 (9.3) | 40.2 (8.5) | 33.9 (9.3) | 0.014 |
| LV mass index, median (IQR), g/m² | 112.9 (91.1, 147.1) | 112.9 (93.1, 152.4) | 112.1 (89.4, 135.2) | 0.497 |
| Resting LVOT gradient, median (IQR), mmHg | 10.0 (6.0, 14.0) | 10.0 (6.0, 17.0) | 9.5 (5.5, 14.0) | 0.514 |
| Valsalva LVOT gradient, median (IQR), mmHg | 12.0 (6.0, 28.0) | 11.0 (7.0, 28.0) | 12.0 (6.0, 25.0) | 0.527 |
| Resting E/e′, median (IQR) | 13.0 (9.7, 16.2) | 14.5 (10.1, 18.0) | 12.3 (9.9, 13.6) | 0.113 |
| **Exercise measurements** |  |  |  |  |
| Exercise time, mean (SD), min | 8.3 (2.2) | 8.3 (2.3) | 8.2 (2.0) | 0.940 |
| Peak workload, median (IQR), W | 100 (100, 125) | 100 (75, 125) | 100 (100, 125) | 0.772 |
| Resting HR, median (IQR), bpm | 68.0 (60.0, 76.0) | 64.0 (56.0, 78.0) | 68.0 (63.0, 73.5) | 0.245 |
| Maximum exercise HR, mean (SD), bpm | 126.7 (23.7) | 125.1 (26.8) | 128.6 (20.2) | 0.599 |
| Resting SBP, mean (SD), mmHg | 126.6 (16.4) | 128.7 (17.6) | 124.2 (14.9) | 0.329 |
| Maximum exercise SBP, mean (SD), mmHg | 179.3 (30.7) | 179.3 (30.7) | 179.2 (31.4) | 0.992 |
| Resting DBP, mean (SD), mmHg | 75.2 (9.8) | 74.8 (10.5) | 75.7 (9.2) | 0.749 |
| Maximum exercise DBP, mean (SD), mmHg | 82.5 (13.4) | 81.5 (13.2) | 83.7 (13.8) | 0.565 |
| Resting RPP (LV systolic pressure), median (IQR), mmHg·bpm | 9,384 (7,910, 11,180) | 9,720 (7,752, 11,259) | 9,214 (7,954, 10,327) | 0.651 |
| Maximum exercise RPP (LV systolic pressure), median (IQR), mmHg·bpm | 26,969 (21,016, 31,464) | 25,905 (21,016, 31,464) | 27,778 (20,755, 31,705) | 0.910 |

CMI – cardiac myosin inhibitor; DBP – diastolic blood pressure; EDV – end-diastolic volume; ESV – end-systolic volume; HR – heart rate; IQR – interquartile range; IVSd – interventricular septal thickness in diastole; IVSs – interventricular septal thickness in systole; LV – left ventricular; LVOT – left ventricular outflow tract; RPP – rate-pressure product; SBP – systolic blood pressure; SD – standard deviation.

CMI-treated patients had lower LV ejection fraction (LVEF) (71.9% vs 74.9%; p=0.029) and fractional shortening (33.9±9.3% vs 40.2±8.5%; p=0.014), and numerically larger end-systolic volume (23.8 vs 15.8 mL; p=0.052). Exercise performance was similar: mean exercise time was 8.3±2.2 minutes, median peak workload 100 W (100–125), and peak rate-pressure product 26,969 mmHg·bpm (21,016–31,464), with no between-group differences in these or in resting and peak heart rate (Table 2).

### Resting myocardial blood flow

Resting MBF was higher in hypertrophied than non-hypertrophied segments in both untreated patients (78.4 [59.6–93.7] vs 55.2 [42.8–67.0] AU/s; p=0.003) and CMI-treated patients (73.1 [46.9–94.9] vs 54.0 [46.9–65.7] AU/s; p=0.005). Resting MBF did not differ between treatment groups in any region or overall (all p≥0.62) (Table 3, Figure 2).

**Table 3.** Myocardial blood flow by protocol stage, myocardial region, and CMI status*.

| **Stage and region** | **No CMI (n = 27)<br>MBF, median (IQR), AU/s** | **CMI (n = 24)<br>MBF, median (IQR), AU/s** | **P** |
|---|---|---|---|
| **Baseline** |  |  |  |
| Hypertrophied | 78.4 (59.6, 93.7) | 73.1 (46.9, 94.9) | 0.678 |
| Non-hypertrophied | 55.2 (42.8, 67.0) | 54.0 (46.9, 65.7) | 0.806 |
| Pooled across regions | 67.2 (57.5, 80.9) | 64.8 (50.2, 78.9) | 0.624 |
| *H vs NH, p* | 0.003 | 0.005 |  |
| **Exercise stress** |  |  |  |
| Hypertrophied | 161.0 (104.4, 237.6) | 193.9 (145.6, 254.2) | 0.193 |
| Non-hypertrophied | 167.1 (121.5, 217.7) | 175.1 (150.0, 229.8) | 0.376 |
| Pooled across regions | 165.3 (131.2, 202.9) | 198.2 (164.8, 247.0) | 0.067 |
| *H vs NH, p* | 0.773 | 0.548 |  |
| **5-minute recovery** |  |  |  |
| Hypertrophied | 139.5 (101.3, 179.6) | 114.5 (81.9, 140.8) | 0.063 |
| Non-hypertrophied | 86.7 (65.6, 107.0) | 76.9 (50.8, 104.3) | 0.444 |
| Pooled across regions | 122.0 (86.7, 137.8) | 99.8 (78.9, 114.2) | 0.238 |
| *H vs NH, p* | <0.001 | 0.016 |  |
| **15-minute recovery** |  |  |  |
| Hypertrophied | 90.5 (60.2, 125.7) | 97.5 (76.0, 113.8) | 1.000 |
| Non-hypertrophied | 57.5 (43.7, 94.8) | 53.8 (43.1, 100.3) | 0.907 |
| Pooled across regions | 80.3 (60.6, 104.6) | 80.1 (61.6, 100.8) | 0.985 |
| *H vs NH, p* | <0.001 | 0.015 |  |
| **Vasodilator stress** |  |  |  |
| Hypertrophied | 106.1 (75.4, 192.2) | 183.5 (111.4, 250.0) | 0.027 |
| Non-hypertrophied | 129.9 (74.0, 183.9) | 144.5 (113.3, 207.6) | 0.070 |
| Pooled across regions | 128.2 (79.6, 173.3) | 181.4 (111.6, 219.4) | 0.025 |
| *H vs NH, p* | 0.904 | 0.407 |  |

AU/s – arbitrary units per second; CMI – cardiac myosin inhibitor; H – hypertrophic; IQR – interquartile range; MBF – myocardial blood flow; NH – non-hypertrophic. \*Pooled analysis averages patient-level MBF across regions.

**Figure 2.**
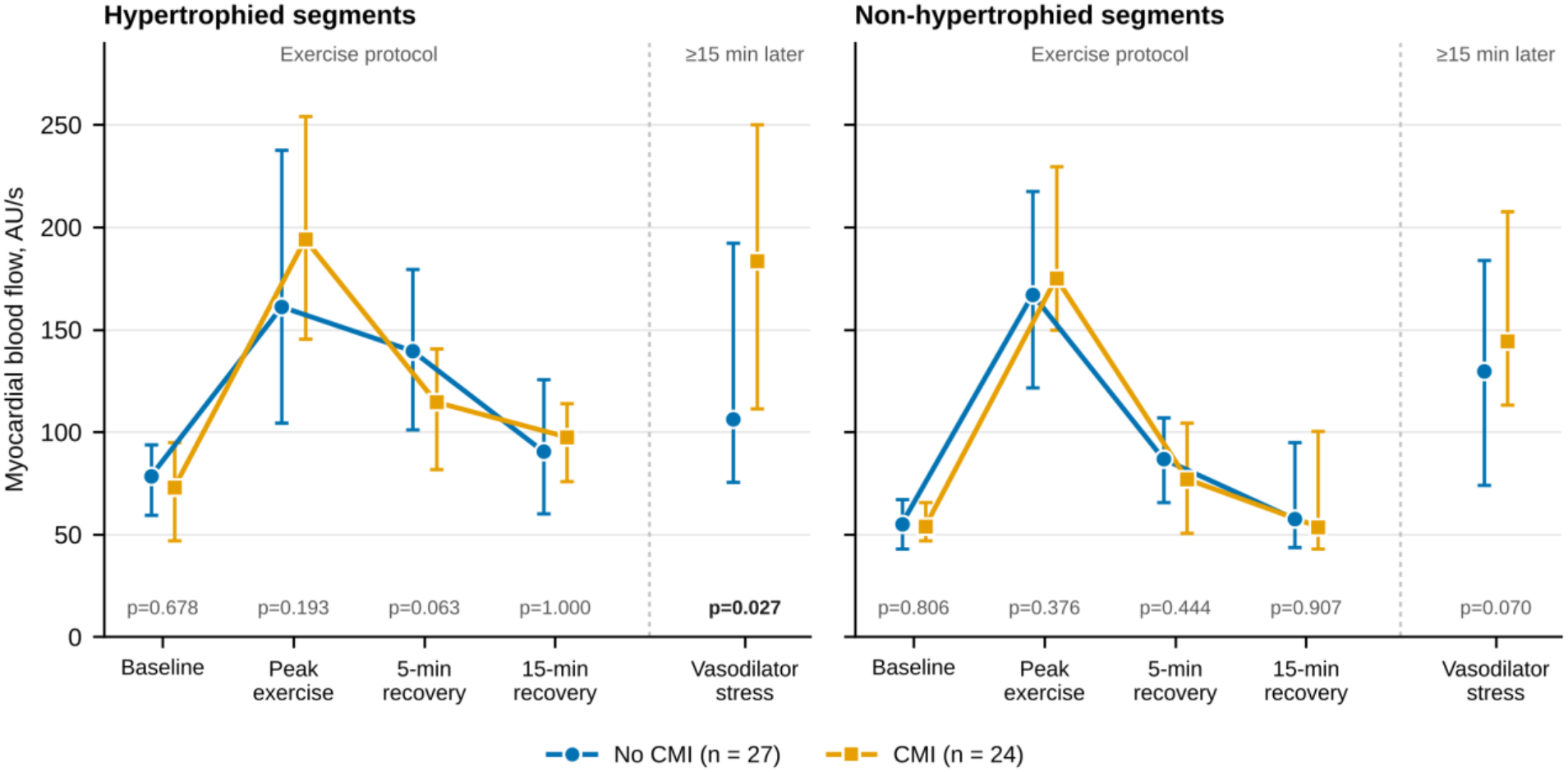
Myocardial blood flow across the study protocol by cardiac myosin inhibitor (CMI) status and myocardial region. Median myocardial blood flow (MBF) at each protocol stage, shown in the order performed, in hypertrophied (left) and non-hypertrophied (right) segments. Error bars show the interquartile range. P-values compare CMI-treated and untreated patients at each stage (Wilcoxon rank-sum test). Resting MBF was higher in hypertrophied than non-hypertrophied segments in both groups (p=0.003 without CMI; p=0.005 with CMI) and did not differ by treatment. AU/s – arbitrary units per second; CMI – cardiac myosin inhibitor.

### Vasodilator stress

In untreated patients, vasodilator CFR was lower in hypertrophied than non-hypertrophied segments (1.60 [1.14–2.47] vs 1.97 [1.58–2.89]; p=0.011) (Table 4, Figure 3). Hyperemic MBF was similar in the two regions (106.1 [75.4–192.2] vs 129.9 [74.0–183.9] AU/s; p=0.904), so the lower CFR reflected the higher resting MBF of hypertrophied segments (Table 3). In CMI-treated patients, CFR did not differ significantly between regions (2.38 [1.73–3.28] vs 2.73 [2.18–3.57]; p=0.145), nor did hyperemic MBF (183.5 [111.4–250.0] vs 144.5 [113.3–207.6] AU/s; p=0.407).

**Table 4.** Coronary flow reserve and change in myocardial blood flow from baseline to peak stress† by CMI status and myocardial region.

|  | **CFR, median (IQR)** |  |  | **ΔMBF, median (IQR), AU/s** |  |  |
| **Stress and region** | **No CMI<br>(n = 27)** | **CMI<br>(n = 24)** | **P** | **No CMI<br>(n = 27)** | **CMI<br>(n = 24)** | **P** |
|---|---|---|---|---|---|---|
| **Vasodilator stress** |  |  |  |  |  |  |
| Hypertrophied | 1.60 (1.14, 2.47) | 2.38 (1.73, 3.28) | 0.006 | 36.7 (10.5, 123.0) | 87.3 (55.1, 154.7) | 0.011 |
| Non-hypertrophied | 1.97 (1.58, 2.89) | 2.73 (2.18, 3.57) | 0.079 | 67.8 (30.7, 121.8) | 85.9 (68.6, 147.8) | 0.062 |
| Pooled across regions | 1.93 (1.44, 2.47) | 2.51 (1.94, 3.52) | 0.018 | 56.5 (27.7, 104.4) | 111.5 (56.1, 160.1) | 0.007 |
| *H vs NH, p* | 0.011 | 0.145 |  |  |  |  |
| **Exercise stress** |  |  |  |  |  |  |
| Hypertrophied | 2.32 (1.49, 2.88) | 2.75 (1.95, 3.78) | 0.141 | 100.0 (36.1, 146.6) | 117.2 (77.7, 172.7) | 0.126 |
| Non-hypertrophied | 3.05 (2.00, 4.22) | 2.93 (2.29, 4.17) | 0.825 | 105.9 (61.9, 157.1) | 113.0 (96.7, 165.2) | 0.457 |
| Pooled across regions | 2.55 (2.02, 3.67) | 2.60 (2.20, 3.99) | 0.345 | 96.3 (62.1, 133.0) | 119.3 (95.0, 187.3) | 0.073 |
| *H vs NH, p* | 0.008 | 0.189 |  |  |  |  |

AU/s – arbitrary units per second; CFR – coronary flow reserve; CMI – cardiac myosin inhibitor; H – hypertrophied; IQR – interquartile range; MBF – myocardial blood flow; NH – non-hypertrophied

**Figure 3.**
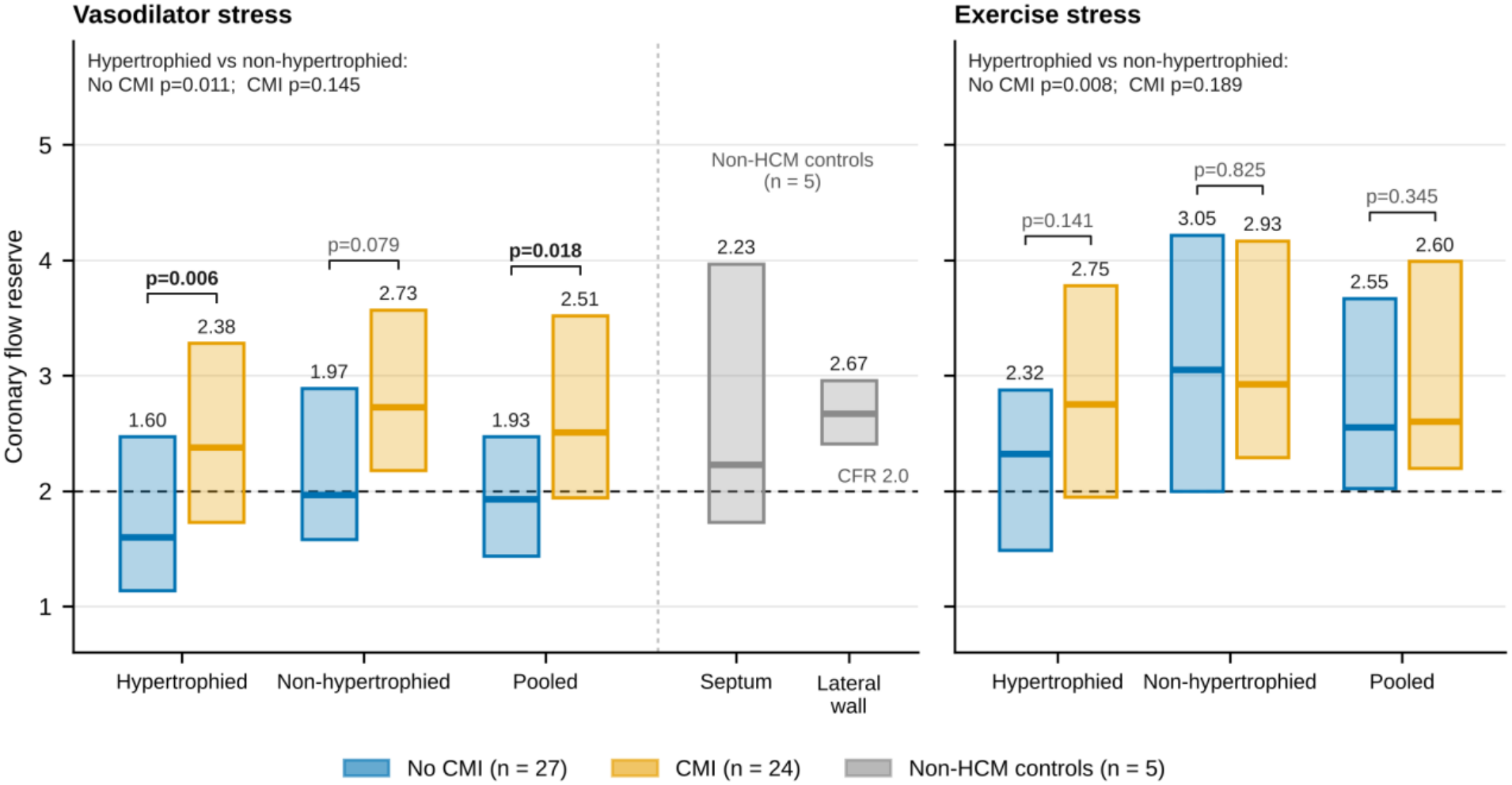
Coronary flow reserve during vasodilator and exercise stress by CMI status and myocardial region. Boxes show the interquartile range and horizontal bars the median (value above each box) of coronary flow reserve (CFR), the ratio of peak stress to resting myocardial blood flow. Brackets give p-values for CMI-treated vs untreated patients (Wilcoxon rank-sum test); p-values for hypertrophied vs non-hypertrophied segments within each group (Wilcoxon signed-rank test) are shown at the top of each panel. The dashed line marks CFR 2.0, below which CFR was considered abnormal. Five non-HCM controls imaged with the same vasodilator protocol are shown for reference and were not formally compared. CMI – cardiac myosin inhibitor; HCM – hypertrophic cardiomyopathy.

Compared with untreated patients, CMI-treated patients had higher CFR in hypertrophied segments (2.38 [1.73–3.28] vs 1.60 [1.14–2.47]; p=0.006) and in pooled regions (2.51 [1.94–3.52] vs 1.93 [1.44–2.47]; p=0.018). In non-hypertrophied segments, CFR was numerically higher (2.73 [2.18–3.57] vs 1.97 [1.58–2.89]; p=0.079) (Table 4). Median CFR was below 2.0 in every region in untreated patients and above 2.0 in every region in CMI-treated patients. Expressed as a ratio of geometric means (CMI vs untreated), vasodilator CFR was 1.55-fold higher in hypertrophied segments (95% CI 1.18–2.04, p=0.002), not significantly different in non-hypertrophied segments (1.26, 95% CI 0.95–1.67, p=0.113), and 1.36-fold higher in pooled regions (95% CI 1.06–1.75, p=0.015).

Because resting MBF was similar, the between-group difference was driven by hyperemic flow. The increase in MBF from rest to hyperemia was larger with CMI in hypertrophied segments (87.3 [55.1–154.7] vs 36.7 [10.5–123.0] AU/s; p=0.011) and pooled regions (111.5 [56.1–160.1] vs 56.5 [27.7–104.4] AU/s; p=0.007), but not in non-hypertrophied segments (85.9 [68.6–147.8] vs 67.8 [30.7–121.8] AU/s; p=0.062) (Table 4, Figure 2). Absolute hyperemic MBF followed the same pattern (hypertrophied 183.5 [111.4–250.0] vs 106.1 [75.4–192.2] AU/s, p=0.027; pooled 181.4 [111.6–219.4] vs 128.2 [79.6–173.3] AU/s, p=0.025; non-hypertrophied 144.5 [113.3–207.6] vs 129.9 [74.0–183.9] AU/s; p=0.070) (Table 3). The between-group shift in the hyperemic increase in MBF (Hodges–Lehmann estimate, CMI minus no CMI) was 50.0 AU/s (95% CI 14.8–85.0; p=0.011) in hypertrophied segments, 42.6 AU/s (12.3–75.4; p=0.007) in pooled regions, and 31.5 AU/s (−1.5 to 60.2; p=0.062) in non-hypertrophied segments. In 6 of 27 untreated patients (22%), MBF in hypertrophied segments was lower during vasodilator stress than at rest (CFR <1.0), compared with none of 24 CMI-treated patients (p=0.024). In non-hypertrophied segments this occurred in 2 of 27 untreated patients and in no CMI-treated patient (p=0.49).

For reference, in five non-HCM controls vasodilator CFR was 2.23 (1.73–3.97) in the septum and 2.67 (2.41–2.96) in the lateral wall, with hyperemic MBF of 342.5 (254.9–447.9) and 243.8 (210.3–342.1) AU/s, respectively (Table S1).

### Exercise stress

In untreated patients, exercise CFR was also lower in hypertrophied than non-hypertrophied segments (2.32 [1.49–2.88] vs 3.05 [2.00–4.22]; p=0.008) (Table 4, Figure 3). Peak exercise MBF was similar in the two regions (161.0 [104.4–237.6] vs 167.1 [121.5–217.7] AU/s; p=0.773), so this difference again reflected higher resting MBF in hypertrophied segments (Table 3). In CMI-treated patients, exercise CFR did not differ between regions (2.75 [1.95–3.78] vs 2.93 [2.29–4.17]; p=0.189).

No exercise measure differed significantly between treatment groups. Exercise CFR was 2.75 vs 2.32 in hypertrophied segments (p=0.141), 2.93 vs 3.05 in non-hypertrophied segments (p=0.825), and 2.60 vs 2.55 in pooled regions (p=0.345). The exercise-induced increase in MBF was numerically larger with CMI (pooled 119.3 [95.0–187.3] vs 96.3 [62.1–133.0] AU/s; p=0.073; hypertrophied 117.2 vs 100.0 AU/s; p=0.126), as was peak exercise MBF (pooled 198.2 vs 165.3 AU/s; p=0.067) (Tables 3 and 4, Figure 2). The corresponding ratios of geometric means for exercise CFR were 1.29 (95% CI 0.96–1.73; p=0.095) in hypertrophied segments, 1.08 (95% CI 0.80–1.44; p=0.618) in non-hypertrophied segments, and 1.15 (95% CI 0.90–1.47; p=0.269) in pooled regions; the between-group difference in the exercise-induced increase in MBF was 35.6 AU/s (95% CI −13.2 to 79.0; p=0.126) in hypertrophied segments, 13.3 AU/s (95% CI −19.1 to 49.7; p=0.457) in non-hypertrophied segments, and 29.4 AU/s (95% CI −4.9 to 69.6; p=0.073) in pooled regions.

In untreated patients, CFR was lower with vasodilator than with exercise stress in both hypertrophied (1.60 vs 2.32; within-patient difference [Hodges-Lehmann] −0.54, 95% CI −0.99 to −0.11; p=0.016) and non-hypertrophied segments (1.97 vs 3.05; difference −0.54, 95% CI −1.66 to −0.02; p=0.037). In CMI-treated patients, CFR did not differ between vasodilator and exercise stress in hypertrophied segments (2.38 vs 2.75; difference −0.31, 95% CI −0.97 to 0.21; p=0.241) or in non-hypertrophied segments (2.73 vs 2.93; difference −0.28, 95% CI −0.87 to 0.27; p=0.338) (Table 4, Figures 3 and 4). The treatment-by-stressor interaction was not significant in hypertrophied (ratio of ratios 1.21, 95% CI 0.90–1.61; p=0.20) or non-hypertrophied segments (1.21, 95% CI 0.91–1.60; p=0.19).

**Figure 4.**
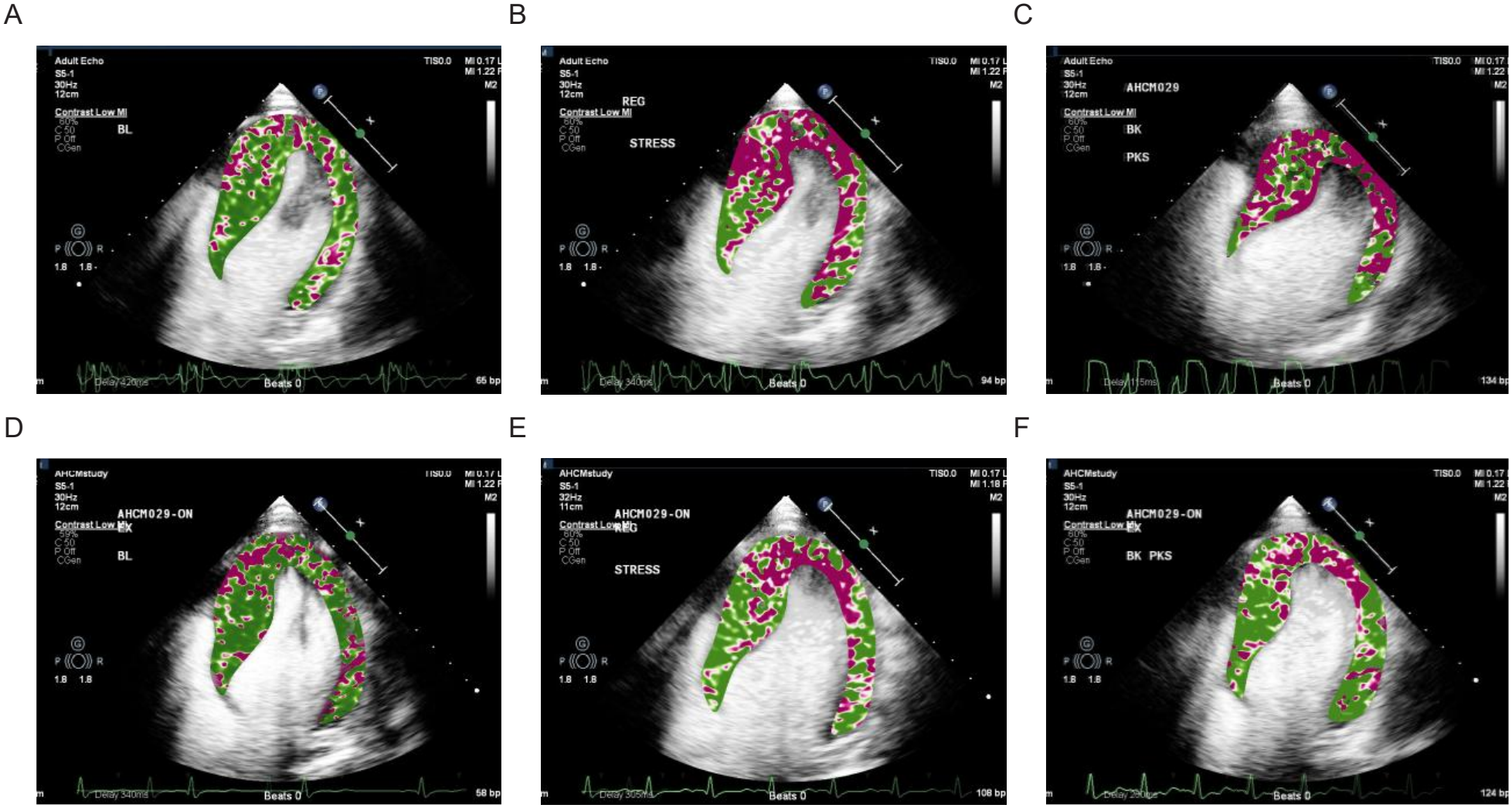
Representative myocardial replenishment with and without CMI therapy. Parametric images of time to myocardial replenishment demonstrating myocardial perfusion during rest (A and D), exercise stress (B and E) and vasodilatory stress (C and F) induced peak hyperemia. The top row shows images from a participant not on CMI therapy and the bottom row from a participant on CMI therapy. Parametric color coding is illustrated for normal (green) perfusion at rest (80% max replenishment <5 sec) and stress (80% max replenishment < 1 sec) and abnormal perfusion (magenta) at rest (80% max replenishment >5 sec) and stress (80% max replenishment > 1 sec). At rest, perfusion is visibly similar using this semi-quantitative method. During both exercise and vasodilatory stress, abnormal perfusion (magenta) is more extensive in the participant not on CMI therapy.

### Post-exercise recovery of myocardial blood flow

In untreated patients, MBF returned toward baseline more slowly in hypertrophied segments (Tables 3 and 5, Figures 5A and 5B). At 5 minutes, MBF in hypertrophied segments was 139.5 AU/s (101.3–179.6) against a baseline of 78.4 (59.6–93.7) AU/s, giving an FRI of 49.6% (−1.3 to 67.2). In non-hypertrophied segments, 5-minute MBF was 86.7 AU/s (65.6–107.0) and FRI was 70.5% (50.3–102.9) (p=0.005 for the regional difference in FRI). At 15 minutes, FRI was 82.8% (58.0–106.5) in hypertrophied and 97.4% (80.5–107.4) in non-hypertrophied segments (p=0.101).

**Table 5.** Fractional recovery index after bicycle stress and decline in myocardial blood flow from peak exercise by CMI status and myocardial region.

| **Recovery timepoint and region** | **No CMI<br>FRI, median (IQR) [range], %** | **CMI<br>FRI, median (IQR) [range], %** | **P** |
|---|---|---|---|
| **5-minute recovery** |  |  |  |
| Hypertrophied | 49.6 (−1.3, 67.2)<br>[−326.3, 135.2] | 63.3 (34.4, 99.1)<br>[0.7, 144.4] | 0.098 |
| Non-hypertrophied | 70.5 (50.3, 102.9)<br>[−16.2, 170.6] | 94.3 (59.2, 100.7)<br>[27.4, 125.5] | 0.387 |
| Pooled across regions | 63.0 (26.7, 83.9)<br>[−127.7, 170.6] | 69.8 (50.6, 103.7)<br>[0.7, 132.4] | 0.207 |
| *H vs NH, p* | 0.005 | 0.198 |  |
| **15-minute recovery** |  |  |  |
| Hypertrophied | 82.8 (58.0, 106.5)<br>[−97.6, 145.7] | 83.4 (69.0, 97.7)<br>[−115.9, 167.0] | 0.898 |
| Non-hypertrophied | 97.4 (80.5, 107.4)<br>[20.4, 160.6] | 96.4 (85.8, 108.2)<br>[−330.0, 128.6] | 0.804 |
| Pooled across regions | 90.7 (71.9, 102.0)<br>[−21.5, 138.1] | 90.6 (77.9, 103.2)<br>[−223.0, 145.6] | 0.509 |
| *H vs NH, p* | 0.101 | 0.050 |  |
| **5- vs 15-minute recovery, p** |  |  |  |
| Hypertrophied | 0.001 | 0.050 |  |
| Non-hypertrophied | 0.048 | 0.135 |  |
| Pooled across regions | 0.001 | 0.024 |  |
| **Decline in MBF from peak exercise to 5 minutes, median (IQR), AU/s** |  |  |  |
| Hypertrophied | 48.9 (−27.7, 78.9) | 49.7 (33.9, 129.0) | 0.082 |
| Non-hypertrophied | 78.3 (38.3, 116.3) | 98.5 (57.1, 126.9) | 0.375 |
| Pooled across regions | 55.2 (21.7, 79.4) | 78.6 (47.8, 129.0) | 0.028 |
| **Decline in MBF from peak exercise to 15 minutes, median (IQR), AU/s** |  |  |  |
| Hypertrophied | 59.2 (15.1, 128.8) | 98.6 (57.6, 153.6) | 0.086 |
| Non-hypertrophied | 102.6 (65.7, 138.4) | 119.3 (85.9, 159.1) | 0.255 |
| Pooled across regions | 90.1 (53.3, 115.0) | 117.7 (78.4, 162.8) | 0.064 |

CMI – cardiac myosin inhibitor; FRI – fractional recovery index; H – hypertrophied; IQR – interquartile range; MBF – myocardial blood flow; NH – non-hypertrophied.

**Figure 5.**
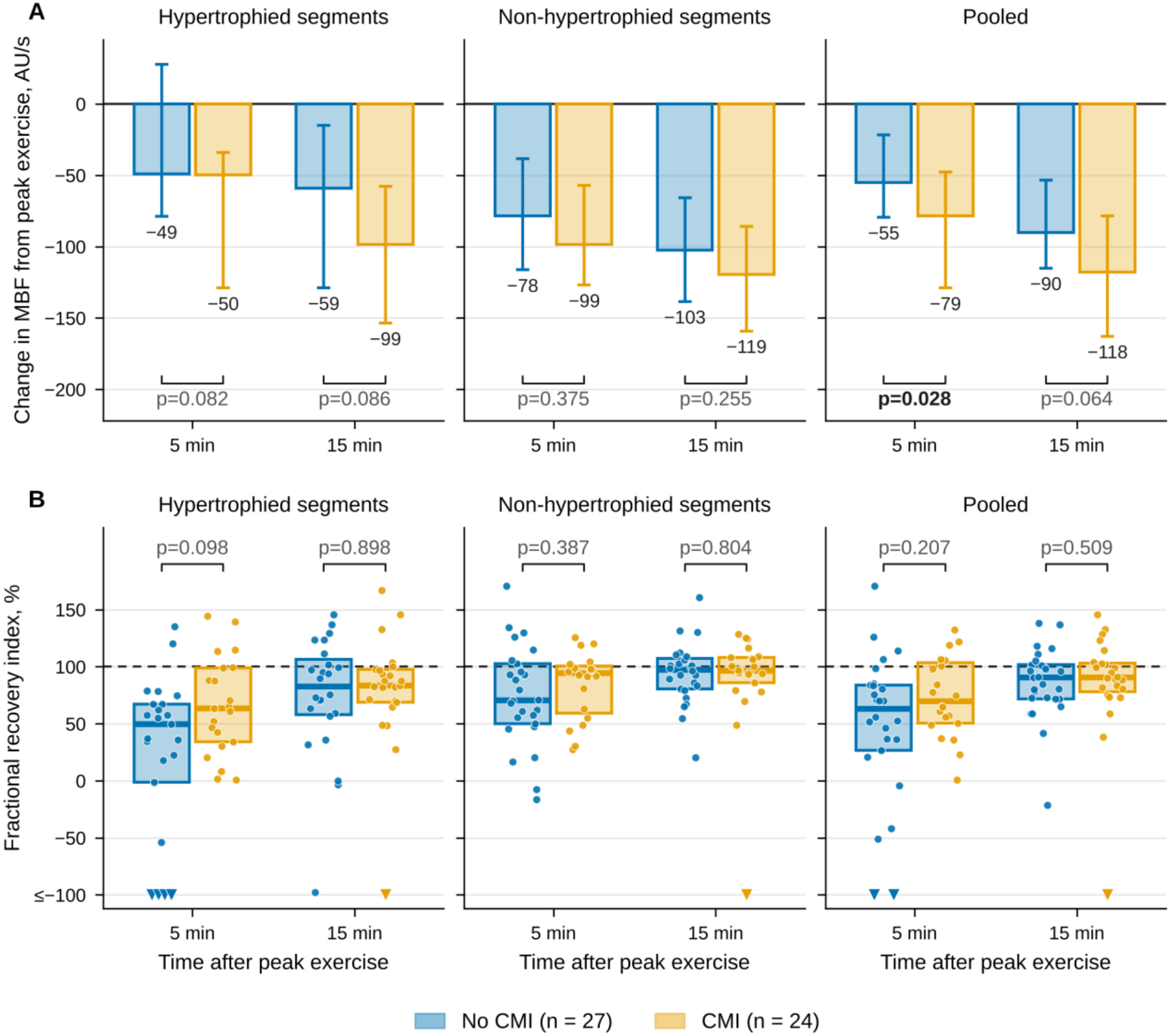
Post-exercise recovery of myocardial blood flow by CMI status and myocardial region. (A) Decline in myocardial blood flow from peak exercise to recovery. Differences in myocardial blood flow between stages of 5- and 15-minute recovery and peak exercise stratified by CMI status and myocardial region. In pooled myocardial regions, MBF declined more from peak at 5 minutes in CMI-treated patients (p=0.028); the difference at 15 minutes was not significant (p=0.064). **(B) Fractional recovery index after exercise.** Fractional recovery index (FRI) is the proportion of the exercise-induced rise in myocardial blood flow that had resolved at 5 and 15 minutes after peak exercise; 100% (dashed line) indicates return to baseline and values above 100% indicate MBF below baseline. Boxes show the median and interquartile range, and points are individual patients. Values below −100% are plotted at −100% (triangles). In untreated patients, FRI at 5 minutes was lower in hypertrophied than non-hypertrophied segments (p=0.005). FRI did not differ significantly between CMI-treated and untreated patients in any region at either timepoint. CMI – cardiac myosin inhibitor. MBF – myocardial blood flow.

In CMI-treated patients, FRI at 5 minutes was 63.3% (34.4–99.1) in hypertrophied and 94.3% (59.2–100.7) in non-hypertrophied segments (p=0.198). At 15 minutes it was 83.4% (69.0–97.7) and 96.4% (85.8–108.2) (p=0.050) (Table 5).

FRI was numerically higher with CMI in hypertrophied segments at 5 minutes but did not differ significantly between treatment groups in any region at 5 minutes (hypertrophied p=0.098; non-hypertrophied p=0.387; pooled p=0.207) or 15 minutes (all p≥0.51) (Table 5, Figure 5B). The absolute decline in MBF from peak exercise to 5 minutes was larger with CMI in pooled regions (78.6 [47.8–129.0] vs 55.2 [21.7–79.4] AU/s; p=0.028), but not within hypertrophied (p=0.082) or non-hypertrophied segments (p=0.375). At 15 minutes the pooled difference was not significant (117.7 [78.4–162.8] vs 90.1 [53.3–115.0] AU/s; p=0.064) (Table 5, Figure 5A). In hypertrophied segments, MBF at 5 minutes after exercise was higher than MBF at peak exercise in 9 of 26 untreated patients (35%) and in 1 of 22 CMI-treated patients (5%) (p=0.013). In non-hypertrophied segments this occurred in 2 of 26 untreated patients and in none of 20 CMI-treated patients (p=0.50).

### Sensitivity analysis

When the CMI group was restricted to the 20 patients on aficamten, the hyperemic increase in MBF remained significantly larger than in untreated patients in hypertrophied segments (75.5 vs 36.7 AU/s; p=0.033) and pooled regions (102.2 vs 56.5 AU/s; p=0.023), although the differences were smaller than in the full CMI group; non-hypertrophied segments did not differ (p=0.107). The pooled difference in 5-minute MBF decline was no longer significant (73.2 vs 55.2 AU/s; p=0.069) (Table S2).

To examine whether the findings depended on LVOT obstruction, we repeated the between-group comparison after excluding the 6 patients with obstruction at the time of study and the 2 CMI-treated patients who had obstructive HCM before treatment, leaving 43 patients with nonobstructive HCM (84%; 23 untreated, 20 CMI-treated). In hypertrophied segments, resting MBF remained similar between groups (ratio of geometric means, CMI vs untreated, 0.92; 95% CI 0.70–1.21; p=0.533), whereas hyperemic MBF (1.59; 95% CI 1.13–2.24; p=0.009) and vasodilator CFR (1.73; 95% CI 1.28–2.35; p<0.001) were higher with CMI treatment. In non-hypertrophied segments, hyperemic MBF was also higher (1.39; 95% CI 1.06–1.82; p=0.019), while vasodilator CFR did not differ significantly (1.29; 95% CI 0.94–1.77; p=0.114). Exercise CFR in hypertrophied segments showed a difference in the same direction that was not statistically significant (1.32; 95% CI 0.98–1.77; p=0.065). These estimates were similar to or slightly larger than those in the full cohort (Table S3).

### Paired analysis

Fifteen patients (11 aficamten, 4 mavacamten) were studied both off and on CMI therapy. Within-patient changes were consistent with the between-group comparison in direction and magnitude for all perfusion measures (Figure 6). On treatment, hyperemic MBF and vasodilator CFR in hypertrophied segments were 1.49-fold higher (95% CI 1.13–1.96; p=0.008) and 1.55-fold higher (95% CI 1.02–2.36; p=0.040), respectively (Figure S2). Exercise CFR in hypertrophied segments was also higher on treatment (1.33-fold; 95% CI 1.03–1.72; p=0.030). Resting MBF in hypertrophied segments was unchanged (0.96; 95% CI 0.65–1.41; p=0.807), and the within-patient and between-group estimates did not differ for any measure (P interaction 0.55 to >0.99).

**Figure 6.**
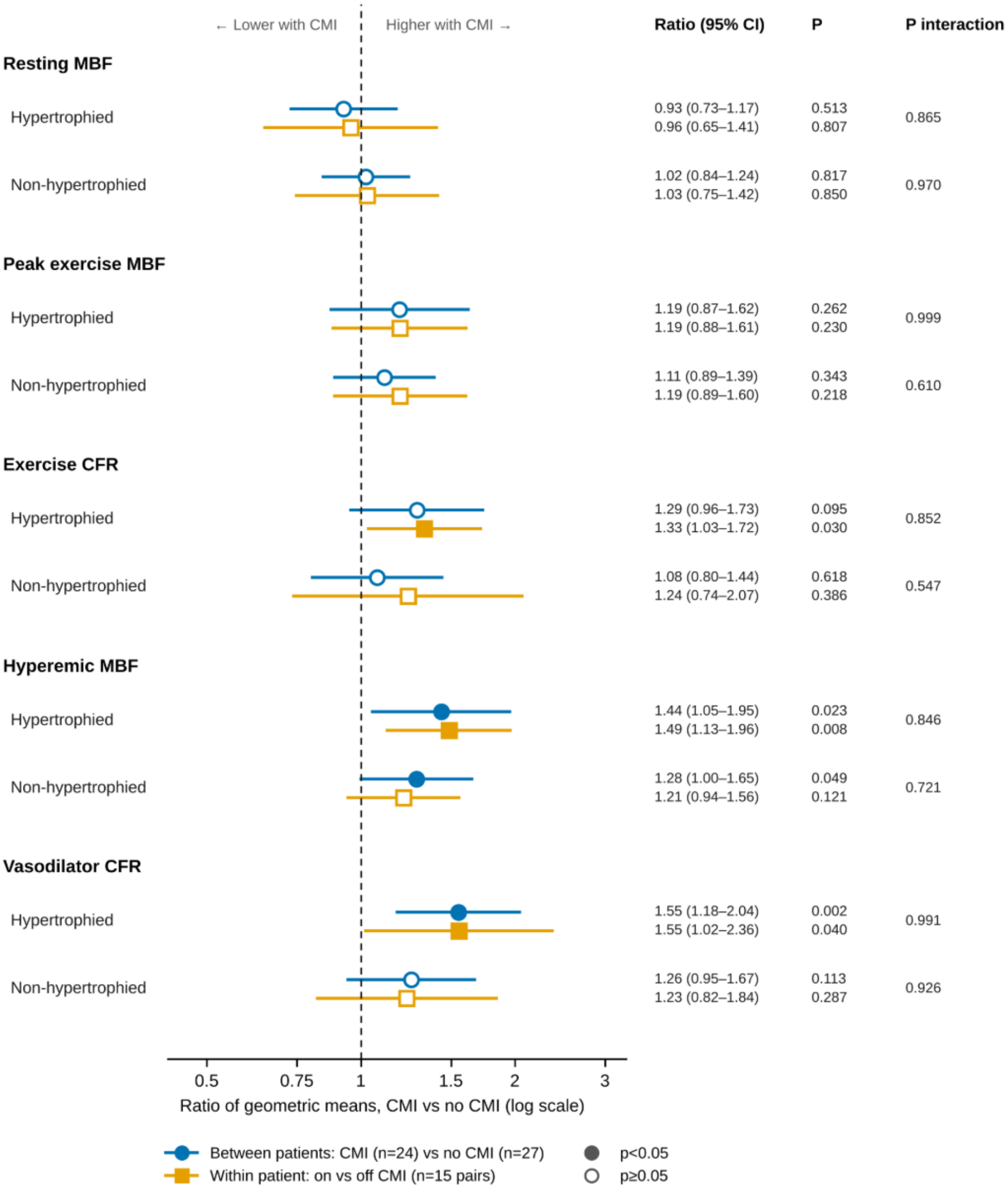
Between-patient and within-patient differences in myocardial perfusion with cardiac myosin inhibitor therapy. Ratios of geometric means (CMI vs no CMI) with 95% confidence intervals for resting, exercise and vasodilator perfusion measures in hypertrophied and non-hypertrophied segments. Blue circles show the between-patient comparison (CMI, n=24, vs no CMI, n=27) and orange squares the within-patient comparison (on vs off CMI, n=15 pairs). Filled markers indicate p<0.05. P interaction tests whether the within-patient and between-patient estimates differ.

## Discussion

In this prospective study of myocardial perfusion under vasodilator and exercise stress in patients with predominantly nonobstructive HCM, CMI use was associated with higher CFR during vasodilator stress. Our study has four main findings: 1) Resting MBF was higher in hypertrophied than in non-hypertrophied myocardium, and this, rather than lower stress MBF, accounted for the lower CFR of hypertrophied segments with both stressors. 2) CMI treatment was associated with higher CFR and a larger ΔMBF_vaso-BL_ in hypertrophied and pooled myocardium during vasodilator stress; with exercise, differences were in the same direction but smaller and not statistically significant. 3) CFR was lower with vasodilator than with exercise stress in untreated patients; the difference was numerically smaller in CMI-treated patients, but the treatment-by-stressor interaction was not significant. 4) In untreated patients, MBF recovered more slowly after exercise in hypertrophied than in non-hypertrophied segments. This persistent post-exercise increase in MBF may reflect an accumulated metabolic oxygen debt. FRI did not differ between treatment groups, although the early pooled decline in MBF after exercise was larger with CMI.

### Regional vs. Global Mechanisms of Microvascular Dysfunction in HCM

CMD in HCM reflects global myocardial processes and regional microvascular mechanisms that blunt CFR through both higher resting MBF and lower hyperemic MBF. In HCM, CMD is present globally, but is most pronounced within macroscopically thick myocardium^3,16,21,37,38^. As in prior studies, resting MBF was higher in hypertrophied regions relative to non-hypertrophied segments^5,11,18,21,39,40^. This regional increase in resting perfusion may reflect the local metabolic demands of expanded myocardial mass and elevated regional wall stress^41–46^. Meeting this demand at rest requires dilation of resistance arterioles, so part of the vasodilator reserve is already used before any stress is applied. In our untreated patients, hyperemic and peak exercise MBF did not differ between hypertrophied and non-hypertrophied segments, so the regional difference in CFR was explained by higher resting MBF. Hyperemic blood flow in hypertrophied zones may nonetheless be compromised by distinct regional structural restrictions including regional vascular disarray and capillary rarefaction that disproportionately reduce the available cross-sectional vascular bed area within hypertrophied segments^1,6,16,18,39^; severe regional hypercontractility and heightened local intraventricular pressures that exert focal mechanical forces that compress intramural vessels in systole and delay their reopening in early diastole, when most anterograde intramyocardial flow occurs^19,20^, and local ischemic remodeling from recurrent, localized supply-demand mismatch that promotes localized ischemic injury and progressive replacement fibrosis^4,5,7,19,20,41–47^.

### Global Drivers: Diffuse Inefficiency, Subclinical Remodeling, and Cardiac-Coronary Coupling

CMD in HCM is not confined to hypertrophied segments^1,21,28,48–50^. In untreated patients, median vasodilator CFR in non-hypertrophied segments was 1.97, just below the threshold for abnormal, consistent with CMD being a global process. Mechanisms driving CMD across the entire LV include diffuse subclinical remodeling, elevated global LV end-diastolic filling pressures and altered chamber compliance, which increase extravascular resistance and reduce trans-myocardial perfusion pressure throughout the LV^5^. In addition, global left ventricular dynamics (systolic contraction, early diastolic recoil, and mechanical suction) modulate microvascular perfusion across the entire heart^22^. Distortions in global diastolic relaxation disrupt this physiological coupling, dampening coronary perfusion pressure regardless of local segmental thickness^51^.

### CMI treatment is associated with higher hyperemic flow and CFR

Compared with untreated patients, CMI-treated patients had higher hyperemic flow and CFR, most prominently under vasodilator stress in hypertrophied segments. A within-patient comparison in 15 patients studied both on and off CMI therapy gave estimates of similar direction and magnitude, including 1.5-fold higher hyperemic MBF in hypertrophied segments on treatment. Because CMIs directly inhibit sarcomeric actin-myosin cross-bridging and not the vascular smooth muscle itself, these differences, if causal, would most plausibly arise from indirect mechanical offloading across both global and regional domains. Globally, CMIs have been reported to improve LV relaxation and reduce filling pressures^33,52–54^. Anterograde coronary flow into the intramyocardial vessels occurs predominantly in diastole, and much of it happens in early diastole as the relaxing ventricle draws blood into the decompressing microcirculation^22,55,56^. The rate of relaxation is therefore a determinant of early diastolic coronary filling. In the normal heart, greater contractility accelerates relaxation, so inotropic stimulation increases early diastolic coronary flow^57^. HCM departs from this coupling: an excess of force-producing actin–myosin cross-bridges increases contractility but impairs relaxation, at increased energetic cost^58^. Impaired perfusion may in turn slow relaxation further. By reducing the number of active cross-bridges, CMIs lower contractility yet improve relaxation, which would be expected to increase early diastolic inflow into the microcirculation. By lowering global chamber stiffness, CMIs may limit microvascular flow reversal, lower overall myocardial work, and restore efficient cardiac-coronary coupling across the entire LV^5,19,20,51^. Regionally, CMIs reduce hypercontractility within thick segments, which may lower peak local wall tension and extravascular compressive forces. This could relieve compression of intramural vessels, allowing them to reopen earlier in diastole and unmasking latent hyperemic reserve within hypertrophied segments. Because maximal LV wall thickness and resting MBF were similar in treated and untreated patients, these findings are more consistent with relief of dynamic mechanical compression than with structural regression of LVH or a change in basal metabolic demand. In keeping with this, MBF in hypertrophied segments fell below resting values during vasodilator stress in 6 of 27 untreated patients and in no CMI-treated patient. A fall in flow during vasodilation may reflect redistribution of flow away from hypertrophied segments or persistent extravascular compression.

### Relevance to nonobstructive HCM

Because substantial LVOT gradient reduction can unload the LV and complicate interpretation, we recruited a primarily (84%) nonobstructive population. Thus, the impaired vasodilator reserve of hypertrophied myocardium in these patients cannot be explained by outflow obstruction. These findings are relevant to ACACIA-HCM, in which aficamten improved symptom burden, NYHA class, peak oxygen uptake and N-terminal pro-B-type natriuretic peptide (NT-proBNP)^59^. Without LVOT obstruction to relieve, these benefits are thought to reflect improved diastolic function and reduced hypercontractility^52,60^. Better perfusion of hypertrophied myocardium, through faster relaxation and less extravascular compression, is one plausible contributor and would also be consistent with reduced wall stress. The association between changes in myocardial perfusion and symptomatic and functional responses to CMIs in nonobstructive HCM requires further study.

### Pharmacological Vasodilation vs. Exercise Physiology

To date, HCM perfusion studies have relied predominantly on vasodilator-based stress imaging^3,4,12,48^. While vasodilators provide a robust interrogation of vasoreactivity, inducing predominantly microvascular smooth muscle relaxation, the effects on cardiac contractility, lusitropy, wall tension, and exercise dynamics may be blunted. Because CMD in HCM is intimately tied to mechanical compression and hypercontractility, reliance on vasodilator stress may mask important physiologic mechanisms within the microvasculature during physical exertion. Unlike pharmacologic vasodilation, exercise recruits cardiac-coronary coupling mechanisms, including enhanced diastolic suction and adrenergic inotropy, which can accelerate relaxation. In untreated HCM, this may partly offset the diastolic limitation to flow, which would explain why CFR was higher with exercise than with vasodilator stress. The same mechanism may explain why the association of CMI treatment with CFR was numerically smaller with exercise: if CMIs act in part by improving relaxation, exercise provides some of that benefit to untreated patients, narrowing the difference between groups, whereas vasodilator stress does not. In addition, flow during exercise rises to meet demand rather than to its maximum, so exercise CFR is less sensitive to differences in reserve. These explanations are hypothesis-generating: the treatment-by-stressor interaction was not statistically significant, and further studies are needed to define the effects of different stressors in patients with HCM.

### Post-exercise Perfusion Recovery

Post-exercise MBF recovery kinetics reflect post-exertional metabolic recovery^61^. Exertion in untreated HCM may incur a regional “ischemic debt” in hypertrophied myocardium. In untreated patients, MBF in hypertrophied myocardium remained elevated at 5 minutes and had not fully returned to baseline at 15 minutes post-exercise. This delayed return to baseline may reflect a prolonged reactive hyperemia, wherein microvascular beds remain dilated to clear an accumulated metabolic oxygen debt generated by high regional demand and restricted hyperemic supply during peak stress. With CMI, the fractional recovery index was numerically higher in hypertrophied segments but did not differ significantly from untreated patients, possibly because the study was underpowered for this measure. The absolute decline in MBF over the first 5 minutes was larger with CMI in pooled regions, but not within either region. In hypertrophied segments, MBF at 5 minutes exceeded MBF at peak exercise in 9 of 26 untreated patients and in 1 of 22 CMI-treated patients. This may represent true post-exercise hyperemia in patients performing a maximally tolerated exercise test. Whether CMI therapy attenuates repeated subclinical subendocardial ischemic episodes requires longitudinal study; if it does, the benefit could extend beyond symptom relief to preventing ischemic myocyte injury, progressive replacement fibrosis and adverse LV remodeling over time^62^.

## Limitations

This study has limitations. First, this was a non-randomized, cross-sectional comparison of treated and untreated patients. However, patients were selected consecutively by a non-treating physician, without considering factors that would influence treatment selection or response, and the results were consistent with a paired within-patient comparison in 15 patients tested on and off CMIs. Second, no formal sample size calculation was performed because, to our knowledge, no prior data were available on the relationship between CMI treatment and myocardial perfusion in a predominantly nonobstructive HCM population from which to estimate an effect size. The sample reflects consecutive enrollment during the study period without adjustment of the sample size based on observed results. Third, obstructive epicardial coronary artery disease was excluded on clinical work-up but not systematically re-evaluated at enrollment. However, none of the exercise or vasodilator stress studies revealed a perfusion abnormality pattern consistent with epicardial coronary artery disease.

## Conclusions

To our knowledge, this is the first quantitative study of the association between CMI therapy and myocardial perfusion, including post-exercise recovery, in a predominantly nonobstructive HCM population. Using MCE, we show that in untreated patients CFR is lower in hypertrophied than in non-hypertrophied myocardium, explained by higher resting flow, and that flow recovery after exercise is slower in hypertrophied segments. CMI use was associated with higher vasodilator CFR, most clearly in hypertrophied segments, both between and within patients; differences with exercise and in post-exercise recovery were smaller and not consistently significant. Because CMIs have no direct vasoactive properties, this association is consistent with an indirect effect on microvascular function through reduced hypercontractility and improved relaxation. Given that impaired CFR has been associated with adverse cardiovascular outcomes and progressive heart failure in HCM, these data support longitudinal studies to test whether CMI therapy improves microvascular function and thereby attenuates ischemic injury in HCM. Whether CMI therapy can be extended beyond HCM to address microvascular function requires further study.

## Data Availability

All data produced in the present work are contained in the manuscript. We are unable to share individual patient-level data.

## Abbreviations

CMIs: cardiac myosin inhibitors
CMD: coronary microvascular dysfunction
CFR: coronary flow reserve
AU/s: arbitrary pixel intensity units per second
CI: confidence interval
FRI: fractional recovery index
ΔMBF _ex - BL_: difference in maximal exercise myocardial blood flow and baseline myocardial blood flow
ΔMBF _vaso - BL_: difference in vasodilator-induced hyperemic myocardial blood flow and baseline myocardial blood flow
HCM: - hypertrophic cardiomyopathy
IQR: interquartile range
LV: left ventricular
LVEF: left ventricular ejection fraction
LVH: left ventricular hypertrophy
LVOT: left ventricular outflow tract
MBF: myocardial blood flow
MCE: myocardial contrast echocardiography
NT-proBNP: N-terminal pro-B-type natriuretic peptide
NYHA: New York Heart Association
ROI: region of interest

## Supplemental

**Figure S1.**
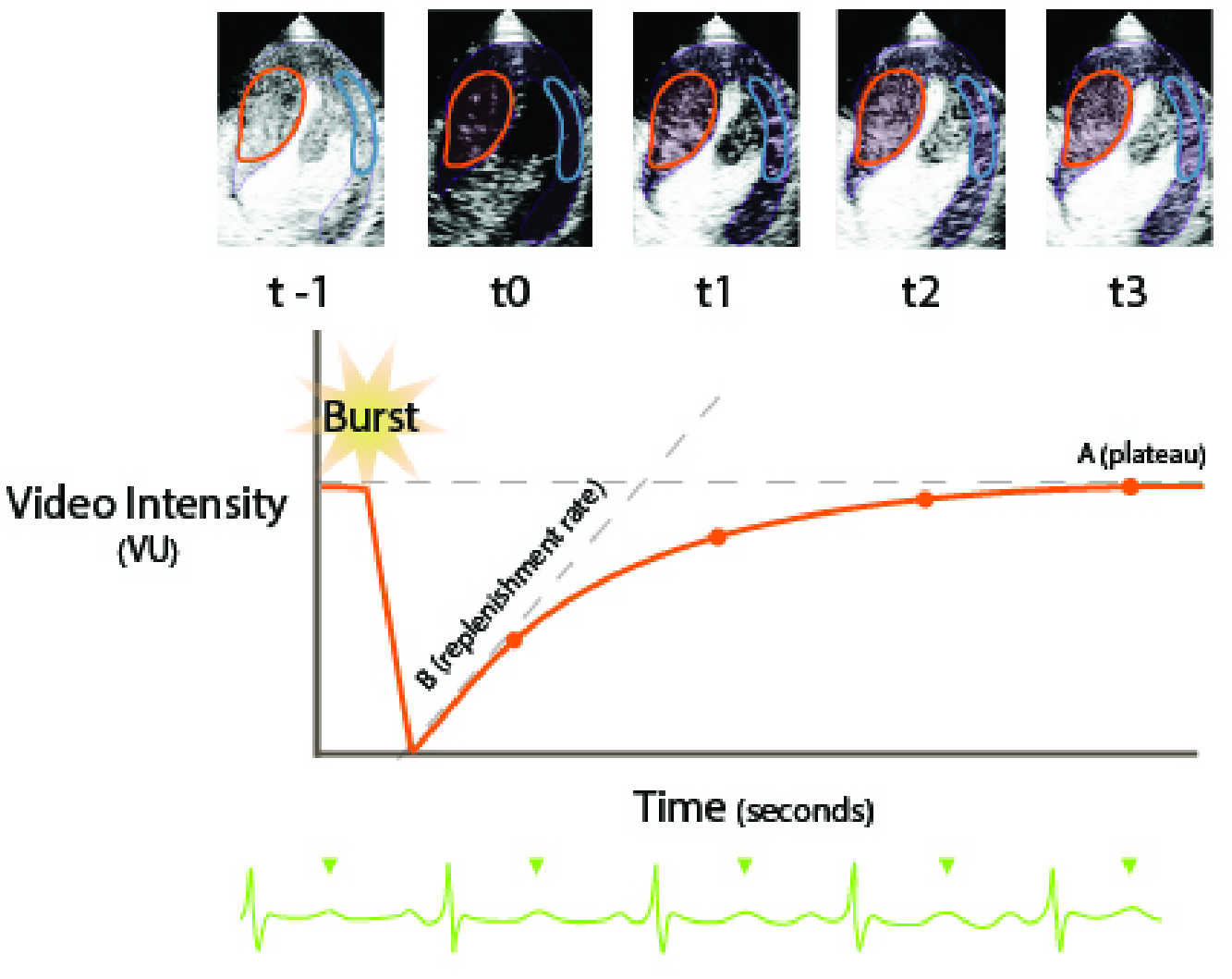
Parametric kinetic modeling. For quantitative analysis, a (B) time-to-replenishment curve is generated for each (A) MCE imaging sequence, which is derived from myocardial microbubble pixel intensity signal fitted to a one minus exponential kinetic model y = A(1 − e−βt) over time, where A is the full replenishment plateau intensity reflecting relative microvascular blood volume and β is the rate constant reflecting microvascular blood flux rate. From the product of A and β, myocardial blood flow is determined in arbitrary pixel intensity units per second (AU/s). The frame at t-1 demonstrates a myocardium completely filled with microbubbles (A at its plateau) before inertial cavitation (burst). t0 is the first frame after burst, where all microbubbles are depleted from the myocardium. Due to the similar rheologic characteristics of microbubbles and red blood cells, microbubble replenishment in the subsequent frames demonstrate the rate, volume, and pattern of myocardial blood flow. Encircled in orange is the hypertrophied region of interest and encircled in blue is the non-hypertrophied region of interest.

**Figure S2.**
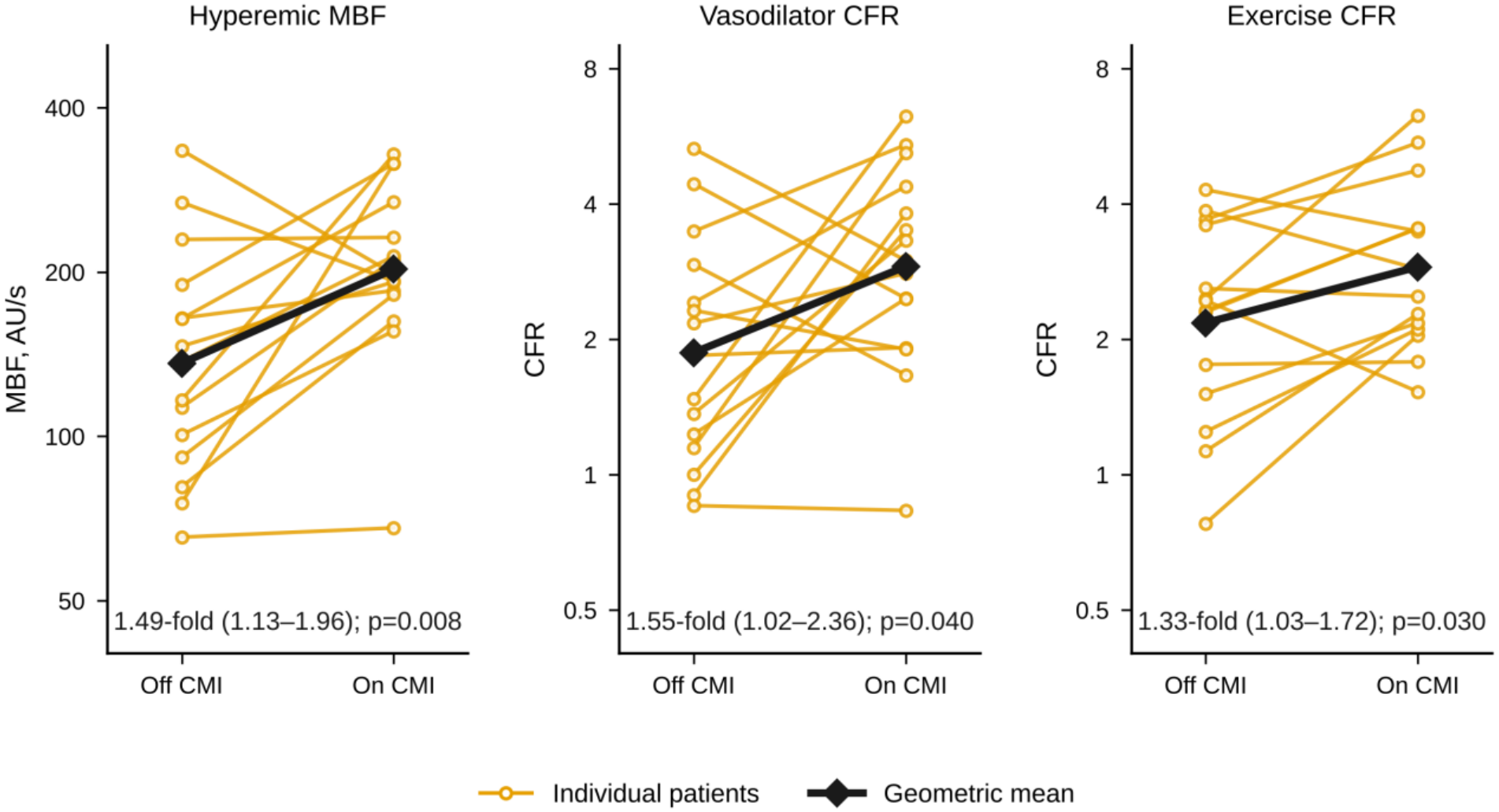
Paired (within patient) change in myocardial perfusion off and on cardiac myosin inhibitor therapy. Hyperemic myocardial blood flow (MBF), vasodilator coronary flow reserve (CFR) and exercise CFR in hypertrophied segments in 15 patients studied both off and on a cardiac myosin inhibitor (CMI; 11 aficamten, 4 mavacamten). Y-axes are logarithmic. AU/s – arbitrary units per second

**Table S1.** Myocardial perfusion at rest and during vasodilator stress in non-HCM controls (n = 5)

| **Stage and region** | **CFR, median (IQR)** | **MBF, median (IQR), AU/s** |
|---|---|---|
| **Baseline** |  |  |
| Septum | — | 85.7 (83.3, 215.1) |
| Lateral wall | — | 78.9 (78.0, 101.2) |
| **Vasodilator stress** |  |  |
| Septum | 2.23 (1.73, 3.97) | 342.5 (254.9, 447.9) |
| Lateral wall | 2.67 (2.41, 2.96) | 243.8 (210.3, 342.1) |

AU/s – arbitrary units per second; CFR – coronary flow reserve; HCM – hypertrophic cardiomyopathy; IQR – interquartile range; MBF – myocardial blood flow.

**Table S2.** Change in myocardial blood flow during stress and recovery by CMI status and myocardial region, restricted to CMI-treated patients taking aficamten.

| **Stage and region** | **No CMI (n = 27)<br>ΔMBF, median (IQR), AU/s** | **Aficamten (n = 20)<br>ΔMBF, median (IQR), AU/s** | **P** |
|---|---|---|---|
| **Vasodilator stress** |  |  |  |
| Hypertrophied | 36.7 (10.5, 123.0) | 75.5 (48.3, 147.0) | 0.033 |
| Non-hypertrophied | 67.8 (30.7, 121.8) | 81.4 (62.0, 147.8) | 0.107 |
| Pooled across regions | 56.5 (27.7, 104.4) | 102.2 (49.9, 160.1) | 0.023 |
| **Exercise stress** |  |  |  |
| Hypertrophied | 100.0 (36.1, 146.6) | 120.0 (72.0, 172.7) | 0.143 |
| Non-hypertrophied | 105.9 (61.9, 157.1) | 106.2 (83.3, 165.2) | 0.711 |
| Pooled across regions | 96.3 (62.1, 133.0) | 119.3 (95.0, 187.3) | 0.098 |
| **5-minute recovery** |  |  |  |
| Hypertrophied | 48.9 (−27.7, 78.9) | 51.0 (17.8, 129.0) | 0.093 |
| Non-hypertrophied | 78.3 (38.3, 116.3) | 79.5 (49.9, 105.7) | 0.728 |
| Pooled across regions | 55.2 (21.7, 79.4) | 73.2 (45.0, 122.0) | 0.069 |
| **15-minute recovery** |  |  |  |
| Hypertrophied | 59.2 (15.1, 128.8) | 98.6 (51.9, 153.6) | 0.143 |
| Non-hypertrophied | 102.6 (65.7, 138.4) | 112.4 (66.2, 154.5) | 0.459 |
| Pooled across regions | 90.1 (53.3, 115.0) | 111.3 (75.4, 162.8) | 0.127 |

AU/s – arbitrary units per second; CMI – cardiac myosin inhibitor; IQR – interquartile range; MBF – myocardial blood flow.

**Table S3.** Association of CMI treatment with myocardial blood flow and coronary flow reserve in all patients and in patients with nonobstructive HCM.

| **Region and measure** | **All patients<br>(n=51; no CMI n = 27; CMI n = 24)** |  | **Nonobstructive HCM<br>(n=43; No CMI n = 23; CMI n = 20)** |  |
|  | **Ratio (95% CI)** | **P** | **Ratio (95% CI)** | **P** |
|---|---|---|---|---|
| **Hypertrophic segments** |  |  |  |  |
| Resting MBF | 0.93 (0.73–1.17) | 0.513 | 0.92 (0.70–1.21) | 0.533 |
| Hyperemic MBF | 1.44 (1.05–1.95) | 0.023 | 1.59 (1.13–2.24) | 0.009 |
| Vasodilator CFR | 1.55 (1.18–2.04) | 0.002 | 1.73 (1.28–2.35) | <0.001 |
| Peak exercise MBF | 1.19 (0.87–1.62) | 0.262 | 1.21 (0.89–1.65) | 0.220 |
| Exercise CFR | 1.29 (0.96–1.73) | 0.095 | 1.32 (0.98–1.77) | 0.065 |
| **Non-hypertrophic segments** |  |  |  |  |
| Resting MBF | 1.02 (0.84–1.24) | 0.817 | 1.08 (0.88–1.32) | 0.467 |
| Hyperemic MBF | 1.28 (1.00–1.65) | 0.049 | 1.39 (1.06–1.82) | 0.019 |
| Vasodilator CFR | 1.26 (0.95–1.67) | 0.113 | 1.29 (0.94–1.77) | 0.114 |
| Peak exercise MBF | 1.11 (0.89–1.39) | 0.343 | 1.10 (0.86–1.41) | 0.442 |
| Exercise CFR | 1.08 (0.80–1.44) | 0.618 | 1.02 (0.75–1.39) | 0.888 |

CFR – coronary flow reserve; CI – confidence interval; CMI – cardiac myosin inhibitor; HCM – hypertrophic cardiomyopathy; LVOT – left ventricular outflow tract; MBF – myocardial blood flow.

